# Comparative Evaluation of Trust-Graded eXplorer for Prioritizing Exploratory Associations in Synthetic and Semisynthetic Data

**DOI:** 10.64898/2026.12.08.26369928

**Authors:** Alwaleed Khalid Shaher Alabdali

## Abstract

**Objective:** To evaluate how exploratory associations are prioritized by Trust-Graded eXplorer (TGX) when the number of findings available for analyst review is limited.

**Methods:** Following a synthetic demonstration, four workflows were compared on 32 generated tables. Up to three findings per table could be selected by TGX, Explainable Boosting Machine (EBM) importance with held-data screening, or marginal or adjusted logistic regression with multiplicity and held-data checks. In a separate locked development benchmark, 49 tables comprising historical clinical covariates and simulated outcomes were evaluated with and without a hospital codebook.

**Results:** Of 72 planted comparisons, 47, 47, 46, and 50 were recovered by TGX, EBM, marginal logistic regression, and adjusted logistic regression, respectively. At least one unsupported finding was selected on 8, 13, 14, and 9 of 32 tables, respectively. Differences in affected-table counts were confined to the proxy scenario. A post-outcome indicator was selected by all four workflows on all eight tables in the recording scenario. With the codebook, the number of development tables with an unsupported Act finding was reduced from 9/49 to 8/49. All 202 supported Acts were retained. In both conditions, the target of ≤7/49 was missed and the other five targets were met.

**Conclusion:** The fewest tables with unsupported findings were observed with TGX. The most planted comparisons were recovered with adjusted logistic regression. Interpretation of the development results is limited by iterative use of the benchmark and patient overlap between Diabetes partitions. Clinical utility was not assessed.

## 1 Introduction

In clinical datasets, patient characteristics are recorded alongside information generated by the delivery of care. In a study by Agniel and colleagues, predictive information was identified in the presence and timing of laboratory orders beyond that contained in the measured values.[1] An exploratory association may therefore be attributable to a recording practice, correlation with another variable, or an underlying clinical process. To distinguish these explanations, analysts need to be able to examine the comparison that was selected and the evidence on which its selection was based.

In Trust-Graded eXplorer (TGX), each nominated comparison is evaluated against a series of statistical and data-quality checks, and a reason is recorded for the assigned review priority. Field-specific codebook information can be incorporated at this final step. Predictive importance, evidence for a specified association, and priority for follow-up are distinct quantities. Of interest here was the number of supported comparisons retained when only a limited number of findings could be reviewed.

The TGX workflow was illustrated with a worked example. Its high-priority reference findings were then compared with those selected by Explainable Boosting Machine (EBM) importance and two logistic regression approaches under a common review budget. In a separate evaluation, performance against prespecified development targets was assessed with and without a Diabetes 130 codebook. The case tables and upstream model fits were held fixed across codebook conditions.

### Statement of Significance

| **Heading** | **Summary** |
|---|---|
| Problem or Issue | Exploratory analyses of clinical tables yield more candidate associations than analysts can review, and some reflect recording practices rather than differences between patients. |
| What is Already Known | Credibility criteria, multiplicity adjustment, and replication on held data are used to screen findings, but a field recorded after the outcome can still replicate on held data. |
| What this Paper Adds | Four complete workflows are compared under a three-finding review budget, and field-specific codebook input is tested on a locked 49-table benchmark, with missed targets reported. |
| Who would benefit | Research and data-quality analysts, and developers of exploratory analysis tools. |

## 2 Related Work

Criteria for identifying and ranking subgroups for further evaluation have been incorporated into Q-Finder.[2] Negative controls have also been used to investigate bias in observational studies.[3] In Q-Finder, subgroup discovery and credibility ranking are followed by testing on independent data.[2] In the Instrument to assess the Credibility of Effect Modification Analyses (ICEMAN), criteria are provided for evaluating effect modification in randomized trials and meta-analyses.[4] In TGX, the evidence for a specific contrast is recorded together with its review disposition, which can also be informed by field-specific metadata. Q-Finder and ICEMAN were considered as methodological precedents. Quantitative comparisons were conducted with the EBM component and logistic screening workflows. In its Explorer step, TGX uses an EBM, a generalized additive model with pairwise interactions,[5] and multiplicity is controlled with the Benjamini–Hochberg procedure.[6]

## 3 Methods

### 3.1 Study design and source data

Three evaluations were undertaken. A single synthetic example was used to demonstrate the workflow. Recovery of planted comparisons and selection of unsupported findings were then assessed on generated tables under a common review budget. Finally, the effect of providing a hospital codebook was evaluated on locked development cases in which outcomes had been simulated conditional on historical clinical covariates. Upstream fits were retained across the paired conditions. The aims, data-generating processes, quantities of interest, methods, and performance measures were described according to the framework proposed by Morris et al.[7] Cohort provenance, extract sizes, and accepted case counts are summarized in Table 1. The original clinical outcomes and treatment effects were not evaluated.[8– 15]

**Table 1.** Source cohorts, accepted case tables, and split records.

| **Source cohort** | **Records per case** | **Accepted cases / proposed cases** | **Reference and repeat split records** |
|---|---|---|---|
| Diabetes 130 | 99,343 hospital encounters | 18/18 | 108 |
| CRASH-2 | 20,207 trauma trial records | 12/18 | 72 |
| International Stroke Trial | 19,435 stroke trial records | 13/18 | 78 |
| Right heart catheterization | 5,735 intensive-care records | 6/18 | 36 |
| Total | Four source cohorts | 49/72 | 294 |

The same prepared extract was used for cases derived from a given source. Repeated hospital encounters were retained in the Diabetes extract. Encounters with death or hospice dispositions were excluded according to the preparation protocol. Patient identifiers were omitted from the analysis tables. Source preparation and example covariates are described in the Supplementary Material.

Six associations were planted in each proposed case. Three were designated strong, two medium, and one weak, with prespecified directions and target marginal odds-ratio magnitudes of 2.0, 1.5, and 1.2, respectively. Log-odds offsets were adjusted and a synthetic binary outcome was resampled for each case, with a target mean outcome rate of 15% in the generating model. Cases were retained when all full-table odds ratios in the planted directions were within 15% of their targets and at least 10 events and 10 non-events were observed on each side of every planted comparison. Contrasts were defined by recorded categories or by membership in the upper quarter of a numeric variable versus the remainder. A row-order term was included in the outcome model. A synthetic calendar field was derived from the same ordering and excluded from the six-contrast truth key.

The 31 previously accepted development cases were retained. Of 28 additional cases proposed under the same generation and acceptance rules, 18 were accepted. Checksums were recorded for the expanded tables, truth keys, and seeds before subsequent development comparisons. The locked benchmark was subsequently used during engine development.

### 3.2 Workflow and paired evaluation

In Explorer, an EBM is fitted on the learning rows to rank variables and nominate pairs. The model is based on a generalized additive approach with pairwise interactions.[5] In Judge, all eligible main effects supplied by Explorer are tested regardless of importance rank. For a multilevel categorical main effect, eligible levels are tested jointly during ordinary discovery. The selected comparison is then tested on held rows in the direction established on learning rows. Data sufficiency, effect magnitude, sensitivity to adjustment and analysis choices, and data quality are also assessed. Benjamini–Hochberg adjustment is applied during discovery and to the directional held-row tests that reach replication.[6] Adjusted-p cut-offs of 0.05 and 0.10 are used for discovery and replication, respectively. An odds-ratio magnitude of at least 1.30 in the reported direction is required on both held and full eligible rows. DoWhy refuters are used where applicable. Software versions are listed in the supplement. Grade A is assigned when all checks are passed. For Grade B, one nonsevere failure is permitted after successful discovery and held-row replication.

In Decision, each finding is assigned to Act, Watch, or Ignore, and the reason is recorded. Act denotes priority for research or data-quality follow-up. Grade A and additional evidence are required, including a nominal held-row 95% Wald odds-ratio interval that excludes 1. Findings assigned to Watch are retained for monitoring or further review. For the internal robustness check in Judge, the selected comparison is estimated on both halves of five 50:50 full-table partitions. Separately, Explorer is refitted in candidate-only mode on each of the five benchmark repeats, followed by Judge and ordinary Decision. Repeatability is scored after the dispositions have been assigned. In the standard pipeline, prediction summaries and a brief are also generated, and split steadiness is ordinarily considered when the reference Act list is determined. The paired procedure was used for the development results reported here.

For each case, an outcome-stratified 70:30 learning/held split was drawn at seed 7, followed by five additional seeded splits. A patient-grouping field was not supplied. Recorded category codes were provided to Decision in the original-input condition. In the codebook condition, field-specific source descriptions were also provided for Diabetes 130. Otherwise Act-eligible comparisons involving explicitly documented missing codes could be assigned to Watch for data-quality review, with the Judge grade retained. The codebook was applied after fitting. No values were imputed. The original inputs were used for the other cohorts in both conditions.[9]

### 3.3 Matched-budget comparison

Eight tables of 3,200 rows were generated for each of four scenarios. Ten binary columns and a common outcome-stratified 70:30 split procedure were used throughout. Under the pure null, all columns were drawn independently of the outcome. In the three signal scenarios, conditional odds-ratio magnitudes of 2.10, 1.65, and 1.35 were specified in an additive logistic model, with directions assigned by seed. In the direct scenario, only the planted predictors and independent nuisance variables were included. In the proxy scenario, a noisy copy of the strongest predictor was also included. In the recording scenario, an indicator was drawn after the outcome, with probabilities of 0.40 for events and 0.18 for nonevents. The comparison was registered internally before fitting, the engine was held fixed, and all generated cases were retained. Generation seeds and scoring rules are provided in the supplement.

Identical rows, columns, outcomes, and partitions were supplied to each workflow. For TGX, ordinary reference Act rules were applied without a repeat filter or codebook. In the EBM baseline, eligible marginal contrasts were ranked by importance estimated on learning rows. In the logistic baselines, eligible contrasts were ranked by learning adjusted p-value. Ties were resolved first by held adjusted p-value and then by column name. For each baseline, learning BH q < 0.05 and directional held BH q < 0.10 were required, together with agreement in direction, an odds-ratio magnitude of at least 1.30 on both held and full tables, and a held 95% Wald interval excluding 1. Marginal odds ratios were used for the EBM and marginal logistic screens. For the adjusted logistic screen, conditional odds ratios were estimated jointly from all ten columns. All ten columns were included in each baseline’s held testing family. Additional checks were applied in TGX, and interactions could be nominated.

At most three review slots were allocated to each workflow per table. Unfilled slots were included in the denominator for supported yield. A finding was scored as supported when the planted binary contrast and direction were recovered, including the exact complement with reversed direction. Proxy, recording, and interaction findings were classified as unsupported under the simulation truth. The numbers of slots filled, supported and unsupported findings, and tables with an unsupported finding were recorded. The entire comparison was run twice from the pinned source revision in the same cloud environment.

### 3.4 Scoring and verification

Six locked measures were calculated for each input condition. A table was counted once if any reference Act was unsupported. Act precision was calculated as the proportion of reference Acts supported under signed scoring. A finding was classified as unsupported if the association was unplanted or if the reported comparison or direction was unsupported.

Synthetic calendar findings were excluded from planted truth, although the calendar and correlated covariates could be associated with the simulated outcome. Unresolved comparisons were tracked separately. All comparisons in Table 3 were resolved. Weak signals were counted as recovered when a supported finding was assigned to Watch or Act. Strong and medium signals were counted toward Grade A/B recall when either grade was assigned to the planted column.

**Table 2.** Signed comparative review results on 32 synthetic tables.

| **Workflow** | **Supported / 96 slots** | **Filled / 96 slots** | **Unsupported / filled** | **Affected / 32 tables** |
|---|---|---|---|---|
| TGX refer-ence Act | 47/96 | 55/96 | 8/55 | 8/32 |
| EBM ranking with marginal held screen | 47/96 | 60/96 | 13/60 | 13/32 |
| Marginal lo-gistic with held screen | 46/96 | 60/96 | 14/60 | 14/32 |
| Adjusted lo-gistic with held screen | 50/96 | 59/96 | 9/59 | 9/32 |

**Table 3.** Locked development outcomes by Decision input.

| **Measure** | **Target** | **Original inputs** | **With codebook** | **Verdict** |
|---|---|---|---|---|
| Cases with an unsupported Act | ≤7/49 | 9/49 | 8/49 | Missed |
| Supported ref-erence Acts | ≥95% | 202/212 | 202/210 | Met |
| Supported weak signals on Watch or Act | ≥25/49 | 25/49 | 25/49 | Met |
| Reference Acts repeating in four or more of five splits | ≥95% | 203/212 | 201/210 | Met |
| Medium plant-ed columns at Grade A/B | ≥79/98 | 81/98 | 81/98 | Met |
| Strong planted columns at Grade A/B | ≥133/147 | 139/147 | 139/147 | Met |

For recorded groups, the reported contrast and direction were checked against planted truth. Exact complements with opposite directions were accepted. For numeric contrasts, the expected outcome direction was determined from the planted effect and the relative proportions of planted-group members in the reported groups. Agreement with that direction and consistent ordering on full and held rows were required. A reference Act was scored as repeatable if the same contrast and direction were assigned to Act in at least four of five further splits. Exactly complementary binary groups with reversed directions were treated as equivalent. Historical exact-label scoring is described separately in the supplement.

Counts were reported with their denominators, and thresholds were evaluated using unrounded fractions. Results were summarized descriptively because source data were shared across cases and observations were reused across splits. For reproducibility assessment, locked inputs were regenerated, Decision outputs were recomputed from archived Judge evaluations, scores were recalculated independently, and Explorer and Judge were refitted on selected splits. The audited builds and coverage of each check are documented in the supplement.

### 3.5 Ethical considerations

This secondary analysis used only publicly available, de-identified clinical covariates paired with simulated outcomes. No participants were recruited or contacted, and no identifiable information was accessed. Patient linkage identifiers were excluded from engine inputs. The Diabetes linkage field was used privately to assess overlap between partitions. Only aggregate findings are reported.

## 4 Results

### 4.1 Worked example: from grade to review priority

A synthetic table of 720 rows with a binary outcome and a planted risk band was generated with the standalone software candidate. On the reference split alone, lower outcome odds were estimated for the usual risk band, with a held odds ratio of 0.181 (95% Wald interval, 0.100 to 0.327). The comparison was graded A by Judge and assigned to Act by Decision. In a second run, “usual” was designated as unavailable in an illustrative field-specific dictionary. The estimate and grade were reproduced, but the comparison was assigned to Watch for review of recording quality. The change in disposition could thus be attributed to the supplied metadata. Commands and outputs are provided in the supplement.

### 4.2 Comparative shortlist outcomes

Equal numbers of planted contrasts were recovered with TGX and the EBM workflow. Each recovered one contrast missed by the other. Fewer slots were filled with TGX, for which the fewest affected tables were observed overall. All 47 contrasts recovered with TGX and three additional contrasts were recovered with adjusted logistic regression. One additional table was affected under adjusted regression because an independently generated nuisance variable was selected in the proxy scenario. Identical signed shortlists and summaries were obtained in both runs (Table 2).

No findings were selected by any workflow on the eight pure-null tables. Between-workflow differences in affected-table counts were confined to the proxy scenario. With TGX, no unsupported finding was selected on any of the eight proxy tables. With each alternative workflow, the designated proxy or an independent nuisance variable was selected on one to six proxy tables. The post-outcome indicator was selected by every workflow on all eight recording tables. Recovery was scored against 72 planted comparisons across the 24 nonnull tables. Scenario-specific results are shown in Figure 1 and Table S6.

**Figure 1.**
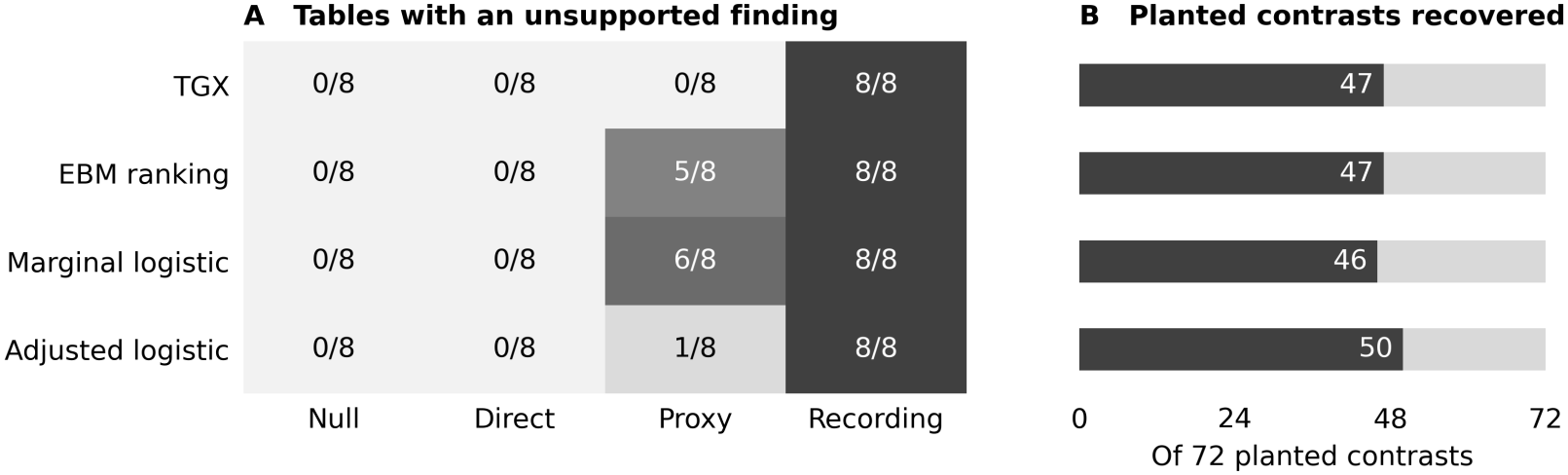
Unsupported findings by scenario and recovery of planted contrasts across scenarios. (A) Number of the eight tables in each scenario on which at least one unsupported finding was selected. (B) Planted contrasts recovered out of 72.

### 4.3 Locked development benchmark outcomes

Five of six development targets were met under both conditions (Table 3). With the codebook, two unsupported reference Acts and nine repeat Acts were reassigned to Watch across three distinct case–comparison combinations. One table was thereby cleared of unsupported Acts. On the other affected reference table, a separate unsupported Act was retained. All changes were observed in Diabetes 130. The affected-table target was missed in both conditions. Source-specific results are presented in Figure 2 and Table S2. Across sources, repeatability was achieved by the same 196 of 202 supported reference Acts under both conditions.

**Figure 2.**
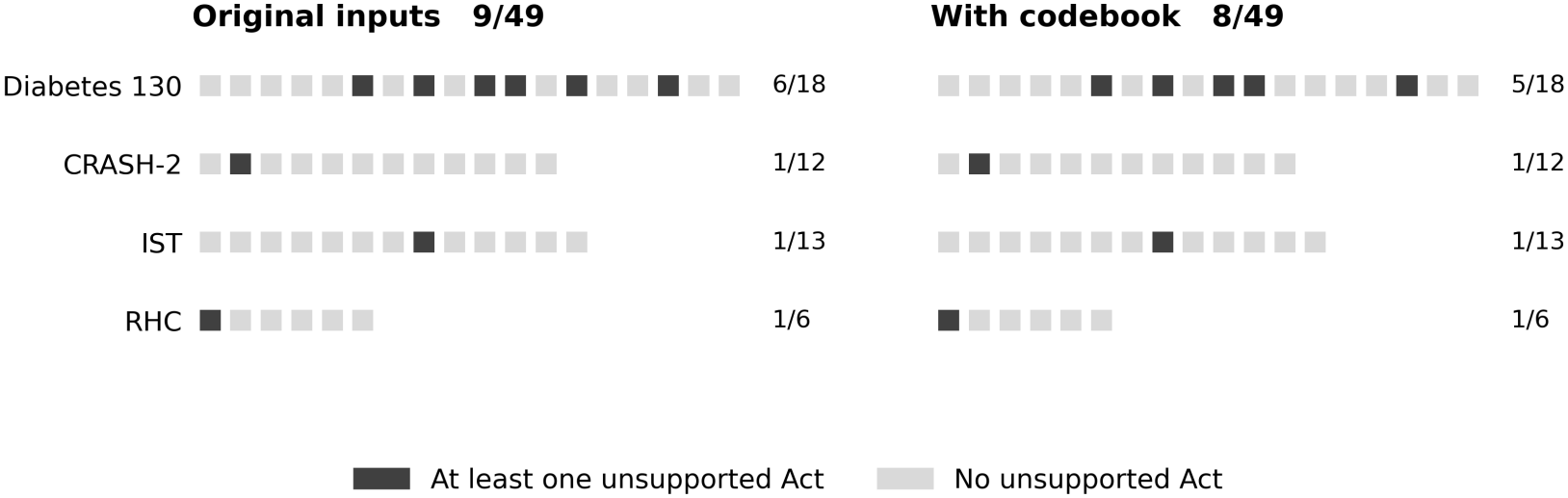
Tables with at least one unsupported Act finding in the locked development benchmark, with original inputs and with the codebook. Each square represents one table, aligned by case across panels. The pooled target was ≤7/49.

Of the weak signals, 15/18 were recovered in Diabetes 130 and 10/31 in the other sources combined. Of 147 strong and 98 medium planted signals, 137 and 79, respectively, were both graded A/B and supported on signed comparison. The nominal weak-effect target was below the minimum magnitude required for Act. In the calibration audit, full-table marginal odds-ratio magnitudes below 1.30 in the planted direction were observed for 44/49 weak contrasts. A different comparison and set of rows were used for the Judge size test.

### 4.4. Reproducibility and partition audit

In the initial audit, 21 locked tables and their truth keys were regenerated from checksum-verified sources. All 21 were reproduced byte for byte. For each condition, all 294 case–split Decision records were reproduced from archived Judge evaluations. All six totals and every source subtotal were independently reproduced. For fresh fitting, all six splits of the lowest-ID case from each source were selected, together with one additional split for each of three case–comparison combinations affected by the codebook. Agreement was obtained on 24 of 27 splits on the first attempt. The remaining three were reproduced on fresh retry and in separate Judge refits using archived Explorer inputs. The first observable discrepancy in each initial run was identified in Explorer.

In a subsequent audit, all 72 proposals were regenerated in a clean environment. The 49 accepted tables and their truth keys were reproduced byte for byte, and all 23 rejection decisions were reproduced. Among 15 sampled fresh fits, the three expected changes in disposition under the codebook were observed, with no changes in the other 12. Across all seven reference fits, signed Act identities under the codebook and signed medium and strong Grade A/B identities agreed with the archive. After the remaining archived hashes had been recovered, complete Decision reports were compared in both modes across all 15 fits. Exact agreement in both modes was observed on three fits. The existing fits were used for this comparison. Verification records are identified in the Supplementary Material.

Patient overlap was observed between learning and held partitions in all 108 Diabetes 130 splits. Across splits, 38.3%–39.5% of held encounters were contributed by patients also represented in learning. The effect of this overlap on benchmark performance was not estimated.

## 5. Discussion

### 5.1. Principal findings and contribution

In TGX, a grade, a review disposition, and an accompanying rationale were recorded for each candidate comparison. Following provision of a codebook, two unsupported reference findings were reassigned from Act to Watch on the same fitted evidence, and all supported Acts were retained. The distribution of unsupported alerts across tables was consequently narrowed by one table, although the development target was missed. Analyst time and effort were not measured.

The importance of field-specific interpretation can be illustrated by code 5 in Diabetes 130. In the admission type field, the code is defined as “Not Available.” In the admission source field, the same code denotes transfer from a skilled nursing facility.[9] By interpreting the code in its specific field, a recording-quality rationale could be supplied for a Watch disposition. Reassignment under the supplied dictionary was evaluated. Alternative approaches to missingness and the clinical usefulness of the Watch label were not assessed.

Under a common review budget, the balance between recovery and unsupported selection varied by scenario. In particular, the association between the post-outcome indicator and the outcome was retained on held rows. The suitability of that indicator for follow-up therefore could not be determined from held-data replication alone. Its timing relative to the outcome had to be established.

### 5.2 Limitations

The controlled comparison was restricted to ten binary columns, three planted main effects per signal table, eight seeds per scenario, and one reference split. Up to three slots could be filled, and shortlist lengths varied. Results must therefore be interpreted for the complete workflows, including eligibility criteria and ranking rules, at the specified review budget. The adjusted logistic baseline was aligned with the additive logistic generating model. Furthermore, the common 1.30 threshold was applied to different odds-ratio estimands in the marginal and adjusted screens. Interaction recovery, stability across further splits, and performance in new cohorts were not evaluated in this comparison. Further comparisons could be conducted with larger families of candidate findings and executable subgroup-discovery workflows.

The development estimates were conditioned on successful calibration. The 49 accepted cases were derived from four cohorts and were used during iterative development. Acceptance rates varied by source, and observations were reused across repeat splits. Patient-disjoint replication was not established in Diabetes 130. Weak-signal recovery was concentrated in one source. Performance in previously unseen cohorts or new clinical settings was not measured.

Observed covariates were retained in the development benchmark, but outcomes were simulated and only a limited family of effects was planted. Genuine marginal associations may be induced by correlation even when a variable is absent from the truth key. The remaining February alert was identified in a synthetic calendar field and provides no evidence of actual seasonal variation in admissions. Seven numeric contrasts had been assigned a historical curve label, although they were defined by upper-quarter membership in the same manner as the other numeric contrasts. Recovery of U-shaped effects was not evaluated. Numeric support was assessed by agreement in direction. Equivalence of group membership and effect size was not required. Column-level Grade A/B recall for strong and medium signals should therefore be interpreted alongside signed comparison scores.

The recorded string None is handled differently by the benchmark CSV loader and the standard pipeline. Two Diabetes laboratory fields were affected, neither of which was a planted column. Discovery or adjustment may nevertheless be influenced by this distinction. A codebook was available only for Diabetes 130, and the disposition rule depends on accurate field descriptions. Transferability would need to be assessed across different recording systems.

Interpretation of the adjusted-p criteria is complicated by correlated tests, repeated encounters, and selection. The transformation q/(1−q) of the held adjusted p-value is used for prioritization in Decision and is labeled “false alarms per catch” in the report. Calibration as an expected false-alarm count per table or final Act list has not been established. In Judge, held outcomes are used to screen for unusually strong single-column prediction, and full-table outcomes are used to screen for encoded outcome rates. Subsequent adjustment or risk-model inputs may be affected. Replication on the held partition should therefore be interpreted as a within-table robustness check with shared preprocessing and outcome-based safeguards. A nominal Wald interval is used as a reporting criterion. Its post-selection coverage was not evaluated. Although the archived Decision outputs were reproduced, the cause of the complete-report discrepancies observed across fresh fitting environments remains unresolved. The independent confirmation data remain sealed.

### 5.3. Clinical relevance and future work

TGX was designed to support the prioritization and examination of associations by research and data-quality analysts. The recording scenario illustrates why the timing and purpose of data collection must be documented. Fields known at the start of analysis can already be specified in TGX. In a future interface, those declarations could be linked to source dictionaries and recording timestamps so that availability at the time of interest could be verified. Validation would be required across different schemas and recording policies.

In future studies, complete workflows could be compared at prespecified review budgets in new patient-disjoint or site-disjoint cohorts. Review time, missed hypotheses, misleading priorities, and disagreement about follow-up could be assessed in an analyst study. The 1.30 odds-ratio threshold was specified for analytical reporting. Clinical materiality, effects on clinical decisions, equity, safety, and patient outcomes require separate evaluation. A subsequent early-stage evaluation in clinical care could be informed by DECIDE-AI guidance. [16]

## 6. Conclusion

Under a fixed review budget, the fewest tables with unsupported findings were observed with TGX, whereas the most planted comparisons were recovered with adjusted logistic regression. The post-outcome indicator was selected by all four workflows. In the locked development benchmark, one fewer table was affected by an unsupported Act when field-specific code definitions were supplied, and all supported Acts were retained. The affected-table target was missed in both conditions. Validation in new settings with documented field provenance is needed before clinical utility can be assessed. The approach is intended for research and data-quality analysts reviewing exploratory associations in tabular clinical data. Its applicability to new cohorts, recording systems, and clinical decisions remains to be established.

## Supporting information

TGX supplementary material

## Data Availability

Source covariates are available from UCI, Vanderbilt Biostatistics, and Edinburgh DataShare under the applicable source terms.[9, 11, 13, 15] The extracts and checksums are listed in the Supplementary Material. The synthetic case generator, comparison runner, and signed summary are versioned with the manuscript source. For the historical benchmark, case regeneration was verified by checksum, and scores can be recomputed from archived per-case results. Row-level extracts, derived clinical cases, and complete archived Explorer and Judge reports are held in private storage. Access to exact analysis artifacts and distribution of derivative materials are subject to applicable permissions and source terms.

https://doi.org/10.24432/C5230J

https://hbiostat.org/data/repo/crash2.html

https://hbiostat.org/data/repo/rhc.html

https://doi.org/10.7488/ds/104

## CRediT authorship contribution statement

Alwaleed Khalid Shaher Alabdali: Conceptualization, Methodology, Software, Formal analysis, Investigation, Data curation, Writing – original draft, Writing – review & editing, Visualization.

## Declaration of generative AI and AI-assisted technologies in the manuscript preparation process

During the preparation of this work the author used OpenAI Codex to assist with software development, benchmark execution, reproducibility checks, public citation verification, and manuscript preparation, and Anthropic Claude to reformat the manuscript and figures for submission. Four internal reviews were performed by AI agents from biostatistical, methodological, clinical, and software engineering perspectives. After using these tools, the author reviewed and edited the content as needed and takes full responsibility for the content of the publication.

## Acknowledgments

CRASH-2 and right heart catheterization data were obtained courtesy of the Vanderbilt University Department of Biostatistics.

