## Supplementary material for "Comparative Evaluation of Trust-Graded eXplorer for Prioritizing Exploratory Associations in Synthetic and Semisynthetic Data": TGX supplementary material

### S1. Analysis inventory

The reproducibility audit used Git commit `cce8ae97e33f6b24f1378df9d823987262094525` and engine tree `ba8c90bf9e570e342bb499046e5f3dc6211ed3b0`. The earlier verified integration was `3dca17a70e73216863bd5109d105be72983e08a2`. The technical parity check reproduced archived Judge-to-Decision output on the audited commit. The analysis dependencies are pinned in `requirements.txt`. The fresh-fit discrepancy check recorded Python 3.13.18 and `interpret-core` 0.7.8, `numpy` 2.5.3, `pandas` 3.0.5, `scipy` 1.18.1, `scikit-learn` 1.9.1, `lightgbm` 4.7.0, and `dowhy` 0.14 in both the archived and fresh metadata. The implementations for the model and robustness checks are documented by the corresponding software projects. Explainable Boosting Machine · DoWhy refutation.

The follow-up used commit `6f6f5de5a631dec2dc161764e6f09d1186e6017f`, engine tree `af7286f6e43e5c8a1c9bdc45ca6b55915ffe066b`, and Linux x86-64 CPython 3.13.5 with all 59 dependency pins. The requirements file SHA-256 was `6fb5bd7b91cc80ee595b38d30e3b85e28c24a17b4396ef6e9f558a866c3da0d2`. The runner set `OPENBLAS_NUM_THREADS`, `OMP_NUM_THREADS`, and `MKL_NUM_THREADS` to 1 and `PYTHONHASHSEED` to 0. Explorer retained its configured EBM worker setting.

The benchmark manifest is `research/overnight/cases4.manifest.json`, SHA-256 `f2fc43c3ac197098864e6016eae38cef546336e811640733a63985e8e4e145a3`. Its design metadata hash is `cff1d8d4a01223d42ff606136d4802da02c026c2dedbc38fc875ee2f60a3b682`. The manifest pins each accepted CSV and truth key. Each key records the planted comparisons, thresholds, directions, and seed. The files are held in a private research workspace.

**Table S1. Source inputs and SHA-256 hashes**

| Source access | Input file | SHA-256 |
| --- | --- | --- |
| UCI Diabetes 130 | `diabetic_data.csv` | `0689e7ec031237dc63031b938805c48377748761a3b26acab621567afa24df97` |
| UCI Diabetes 130 | `IDS_mapping.csv` | `f1bb82b471cb34649352597572c9b1fb00bd27f77b9f5a22a03dc3eb1039749e` |
| Vanderbilt CRASH-2 | `crash2.dta` | `721882e447bdb3aa0d3e76d26378be26b54c91c2676bf277a5c20d9d82e8d65f` |

| Source access | Input file | SHA-256 |
| --- | --- | --- |
| Edinburgh DataShare IST v2 | `IST_corrected.csv` | `a350aed2329bbcde23c05caaa96b9275b44b017adecc2fd02231d590454695d5` |
| Vanderbilt RHC | `rhc.csv` | `9ef4ab578be4b40ad5d97d3a7e08ffdc1f9f76aeeefee51b4996e4221556f8e8` |

The Diabetes extract included admission and discharge fields, including discharge disposition. CRASH-2 retained characteristics available at randomization plus the derived randomization date, with treatment assignment absent from the prepared table. IST retained randomization-time data, including assigned aspirin (`RXASP`) and heparin (`RXHEP`). RHC is an observational extract that includes the first-day catheterization indicator. The prepared fields therefore have different observation times and cannot all be interpreted as predictors available at a single point in care.

### S2. Case generation and verification

The preparation scripts are `datasets/diabetes130/fetch.py` and `datasets/open_sets.py`. Case generation uses `research/overnight_cases4.py` and its predecessor `research/overnight_cases2.py`. Version 4 retains all 31 accepted version 3 cases and extends the proposal sequence by 28 seeds, producing 18 additional accepted cases under the same rules. The synthetic outcome includes a row-order term. The synthetic calendar uses the same row ordering and is outside the six-contrast truth key. The generator ranks nonmissing numerical values before dividing them into quarters, with ties ordered by row position. The audit reconstructed the marginal 2×2 comparison for each planted effect. All 294 planted odds ratios agreed with the truth keys at their recorded precision and met the ±15% window. The smallest observed cell contained 59 rows. There are also 294 case–split records per mode, a separate unit of analysis.

`research/paired_development.py` defines the historical base runner and registered targets. `research/numeric_replay.py` documents and implements the signed numeric support rule. The Table 3 readback additionally compares both Decision input modes and uses the exact binary-complement repeatability rule in S4. The private replay and scoring artifacts record this analysis. Each case uses reference seed 7 and five further splits. For repeat index `i = 1..5`, the split seed is `int(np.random.default_rng(case_seed + 7919 * i).integers(1, 10**6))`. The splits are stratified by outcome at the row level. Every archived Explorer and Judge record agreed on the held-row position fingerprint. The audit checked that each of the 49 reference and 245 repeat identities occurred exactly once per mode.

Judge applies a strict adjusted-p cutoff below 0.05 at discovery. This step includes adjustments for shape selection where applicable. In the ordinary held family, Benjamini–Hochberg uses the stored one-sided probabilities rounded to four decimal places. Held replication requires the resulting adjusted p-value to be below 0.10 and the same direction as on learning rows. The 1.30 size floor applies to the reported direction for the Judge-selected size contrast on held and full eligible rows. Ordinary Decision further requires the held nominal 95% Wald interval to exclude no effect for Act. Judge forms the interval by exponentiating the log-odds estimate plus or minus 1.96 standard errors. Its internal split check fits on both halves of five full-table partitions. This differs from the five benchmark repeats of the full fit and disposition workflow. Decision ranks findings using its documented rules. The held adjusted p-value `q` is transformed as `q/(1-q)` for prioritization and displayed as “false alarms per catch.” The evaluation did not calibrate that quantity against observed false-alarm counts. The codebook checks the selected categorical focus by field and value for explicit missing meanings in eligible main or pair comparisons. The benchmark supplied it only for Diabetes.

Explorer fitting and its outcome-based candidate screen use learning rows. Cleaning precedes the split and Judge’s numerical imputation and scaling use the full table. Judge screens single-column predictiveness on held rows and screens for encoded outcome rates using the full outcomes before choosing eligible adjustment inputs. The encoded-rate screen can also affect the variables supplied to the learning risk model. Rare-category pooling uses learning rows. These implementation details are relevant when interpreting held evidence as an internal check. Explorer (private research archive: `engine/ml_explore.py`) · Judge (private research archive: `engine/judge.py`).

For archived replay, Decision recomputed both input conditions from each stored Judge report. An independent scoring implementation used the same input preparation and group reconstruction to recover the reported contrasts. It recalculated support labels, repeatability, and all six measures and source subtotals without calling the project aggregation or scoring functions. An additional fresh-fit check reran Explorer through Decision on all six splits for the lowest-ID case from each of the four sources and sampled one split for each of the three case/comparison identities affected by the codebook. Twenty-four of the 27 matched on the first attempt. The initial mismatches were `crash2_3004` seed 58434, `diabetes130_3001` seed 455185, and `ist_3002` seed 7. All three matched on a fresh retry and in separate Judge refits using the archived Explorer inputs. The initial discrepancy receipts record hashes and equality checks. Their signed decision inventories are unavailable.

Source rebuilds matched all 18 Diabetes case CSVs and truth keys plus `crash2_3004`, `ist_3002`, and `rhc_3003`. A separate Diabetes audit used patient identifiers retained only for reconstructing partition membership. Learning and held sets shared 8,573–8,870 distinct patients per split. The overlap rate reported in the manuscript uses held encounters as its denominator.

The follow-up on `6f6f5de` in a clean Python 3.13.5 environment regenerated all 72 proposals. Acceptance matched the locked design for all proposals. All 49 accepted CSVs and truth keys matched their pinned SHA-256 values, and the 294 reference and repeat seed identities matched the archive. The fixed follow-up sample comprised the highest-seed accepted reference from each source, the five repeats of that RHC case, three previously divergent splits, and three sampled codebook movements. The three expected moves and 12 unchanged controls agreed with the archive. The seven reference fits matched the signed codebook Act and signed planted medium and strong Grade A/B inventories. The six fits with archived complete Decision hashes available in the follow-up workspace comprised one CRASH-2 split, four Diabetes splits, and one IST split. Both modes matched on the CRASH-2 split. In a control on `diabetes130_3001` seed 455185, three fits on the follow-up runner agreed, including one at the initial audit commit. All differed from the Modal report hashes. Compared with archived Explorer output, 19 of 42 driver importances changed and the nominated pair set stayed the same. The cause of the cross-environment difference remains unresolved. Scientific verification follow-up (private research archive: `research/overnight/receipts/tgx-scientific-followup-2026-11-27.md`).

### S3. Source-specific results and disposition changes

Values outside parentheses use original inputs. Where the codebook changes a result, its value is given in parentheses. The development targets are defined for the pooled benchmark.

**Table S2. Reference outcomes by source**

| Source | Affected tables | Supported Acts | Weak Watch or Act | Repeatable Acts | Medium A/B | Strong A/B |
| --- | ---: | ---: | ---: | ---: | ---: | ---: |
| Diabetes 130 | 6/18 (5/18) | 79/86 (79/84) | 15/18 | 82/86 (80/84) | 35/36 | 54/54 |
| CRASH-2 | 1/12 | 46/47 | 4/12 | 44/47 | 19/24 | 35/36 |
| IST | 1/13 | 62/63 | 6/13 | 62/63 | 24/26 | 38/39 |
| RHC | 1/6 | 15/16 | 0/6 | 15/16 | 3/12 | 12/18 |
| Pooled | 9/49 (8/49) | 202/212 (202/210) | 25/49 | 203/212 (201/210) | 81/98 | 139/147 |

In both conditions, 196/202 supported reference Acts recurred at the required frequency. The source counts were 78/79 Diabetes 130, 43/46 CRASH-2, 61/62 IST, and 14/15 RHC. The codebook changed three signed comparison identities, all unplanted and each with reported direction “lower.”

**Table S3. All codebook-driven moves from Act to Watch**

| Case | Comparison | Code description | Reference moves | Repeat moves | Table cleared |
| --- | --- | --- | ---: | ---: | --- |
| `diabetes130_3041` | Admission source 17 | NULL | 1 | 4 | No |
| `diabetes130_3049` | Admission type 5 | Not Available | 1 | 4 | Yes |
| `diabetes130_3069` | Admission type 6 | NULL | 0 | 1 | No reference change |

### S4. Comparison identity and the historical score

For categorical support, the scorer accepts an exact planted group with its planted direction or its exact complement with the opposite direction, on recorded rows. For numerical support, the scorer reconstructs the reported focal and reference groups on full and held rows and compares the fraction of members of the planted group in each reported group. The resulting ordering must be consistent across full and held rows, and its sign, combined with the planted outcome direction, must agree with the reported direction. This is a direction check. The score does not quantify how much the reported groups overlap the planted groups or require matching effect magnitudes. For repeatability, exactly complementary binary claims with opposite reported directions count as the same contrast.

The earlier exact-label readback kept unresolved comparisons in the denominator and tracked them separately. A verdict is blocked when the unresolved items could change it. Its affected-table result was 8/49 known affected with 33 further unresolved tables for original inputs and 7/49 known affected with 34 further unresolved tables with the codebook. Under the uncertainty rule, the codebook condition was blocked at the threshold. Exact-label Act repeatability was 195/212 and 193/210, respectively. The exact binary-complement definition gives eight additional repeatable Acts in each condition. The main analysis reports the locked metrics that include numerical direction replay and exact binary-complement scoring.

The historical Diabetes report uses a separate 69,973-row first-stay cohort. The fresh Judge comparison reproduced the dated 26 November analytic fields and matched 58/62 signed rows in the 20 November pin. The Grade B insulin focus changed from `Down` (higher, OR 1.224) to `No` (lower, OR 0.847). That discrepancy concerns the historical acceptance report, outside the paired benchmark. Dated historical comparison (private research archive: `research/overnight/receipts/diabetes130-judge-2026-11-26.md`) · Scientific verification follow-up (private research archive: `research/overnight/receipts/tgx-scientific-followup-2026-11-27.md`).

### S5. Verification receipts

The exact score and replay receipts are private. The SHA-256 digests identify the artifacts used for this manuscript.

**Table S4. Initial verification artifacts**

| Artifact | SHA-256 |
| --- | --- |
| `independent-scores.json` | `9f7d51d6efb9c712159769777402378d334e707bff0d6baafbea0bfe2a175d08` |
| `historical-exact-scores.json` | `387e5554a135d91b2741d22315cf9f2aea67d909ef609fc56f461c037f73bd1c` |
| `fresh-summary.json` | `a9885c63db4f4106423cc928ba6ece885f99c02e7f9f36673336ca73ec43a75a` |
| `diagnostic-summary.json` | `20213c61ff970747984a87db147bcb26af0b4b5da0487f6f7da6c780bfe31efe` |
| `diabetes-patient-overlap-summary.json` | `1d32624fcc9a931094b422fee6b1039db3f470ecaac9d21fdf63bf318089a808` |

The follow-up artifact manifest `AUDIT-SHA256SUMS` has SHA-256 `38684f289a97cc3ad35f27db4dba3026d94d2140d0f9beac00058cde17516ef5`.

**Table S5. Follow-up verification artifacts**

| Artifact | SHA-256 |
| --- | --- |
| `independent-readback.json` | `15df8340df2464066129b8b916a0934be2d2cca0f19c7d7a31aed8f219ee27fe` |
| `fresh-comparison.json` | `aa206d27f7ba6967cfad5880524cbb366a1d642dd709b49549cf460d84ad5574` |
| `diabetes3001-control-check.json` | `36c8c7f0b28b54fc41ef24791c02737d7f384b324fc19c89e3a1923798d26c96` |
| `patient-overlap.json` | `13e0cd96fb34d83fbfe356541e6c2aa3fd5fafe21c945fc53eacf01ad0e4b3f9` |

| Artifact | SHA-256 |
| --- | --- |
| `historical-diabetes-check.json` | `821e83adf18622d41711723ed9d46d00a7751978ae9df775ac55bbce5fa9e0b0` |

A repeat analysis requires the pinned engine, environment, case manifest and seeds, plus the paired Decision and signed-scoring wrappers. Archived parity also requires the corresponding Explorer, Judge, Decision and score receipts. The public sources in Table S1 identify the inputs for regeneration. External access to the exact analysis package, including approval for any derived clinical covariates, is pending.

The initial 15-fit follow-up compared six complete report pairs and matched one. Recovery of the four archived technical source receipts extended the hash comparison to all 15 of those same fits. Three matched in both input modes. No additional model fits were involved. The extended comparison audit (private research archive: `research/evidence/paired-review-fresh-hashes-2026-11-27.json`) records each pair of hashes and the original verification scope.

The paired review scripts provide a count-only readback of the six locked measures and a separate historical exact-label score, plus case regeneration from exact locally supplied source extracts. An additional permission-controlled run validated and isolated a 29-file source export at the archived audit revision. It recomputed Decision and signed scoring from the saved Judge evidence, matching all 294 complete reports in both modes and all four cohort score receipts. This check used the original archived fits. Clinical inputs and complete Judge reports remain in controlled storage. Institutional and source terms govern whether and how to share the reproduction materials. Research entry points (private research archive: `research/README.md`) · Private replay run.

### S6. Worked example and comparative review benchmark

#### Reproduce the worked example

The standalone candidate’s fixed generator produces 720 rows without source cohort data. The illustrative codebook labels an existing synthetic value as unavailable to demonstrate what Decision does with that metadata. It keeps the input and upstream fit settings fixed across the two reference-only commands. From the source checkout with Python 3.13 and pinned requirements installed, use fresh output directories.

```
python release/reproduce.py tgx-example
printf 'risk_band,description\nusual,Not Available\n' > tgx-example/example-codes.csv
python engine/pipeline.py tgx-example/synthetic.csv --outcome outcome --steady 0 --out tgx-reference
python engine/pipeline.py tgx-example/synthetic.csv --outcome outcome --steady 0 \
  --codes tgx-example/example-codes.csv --out tgx-with-codebook
```

Inspect `judge/judge_findings.json` and `decision/decisions.json` within each output. The signed identity `risk_band=usual`, lower, has Grade A and a held OR of 0.181 (nominal 95% Wald interval, 0.100–0.327) in both runs. It moves from Act to Watch with reason `codebook_missing`. The brief number check passed in both arms. The reproduction script’s own two runs include one repeat and exercise a different Decision configuration.

### Reproduce the synthetic comparison

The runner was committed with the protocol at `09184d2251f9675119f548a6e676afe0366edd91` before fitting. The study uses seeds 82400–82431, eight successive seeds for each scenario in the order shown below. Each case has 3,200 rows and ten binary columns. The pure-null cases have independent predictors and outcomes. The remaining scenarios assign the three logistic coefficients and their signs by seed. The proxy copies the strongest planted predictor with a 23% probability of flipping its value. The post-outcome indicator is sampled at 0.40 for events and 0.18 for nonevents. This indicator can genuinely predict the outcome while remaining outside the planted-contrast truth. The generator retains all cases. The common split uses seed 7, and the runner verifies that Explorer, Judge, and the comparators use the same held positions.

The fit ran on private Linux x86-64, Python 3.13.5 with the repository’s 59 exact pins, including `interpret-core` 0.7.8, `statsmodels` 0.15.0, `numpy` 2.5.3, and `scipy` 1.18.1. The marginal logistic coefficients and standard errors come directly from 2×2 cell counts. The adjusted coefficients use a binomial GLM with an intercept and all ten predictors. The learning and held BH adjustments each use the full ten-column family. The one-sided held test uses the learning sign. Ranking by EBM importance uses TGX Explorer’s fitted learning EBM, so this comparison assesses a ranking component under the shared marginal screen. Every TGX pair uses a slot and falls outside the single-column truth. Each method may leave slots empty. The unsupported fraction conditions on using a slot, so it is undefined when none are used.

```
OPENBLAS_NUM_THREADS=1 OMP_NUM_THREADS=1 MKL_NUM_THREADS=1 \
  PYTHONHASHSEED=0 LOKY_MAX_CPU_COUNT=1 \
  python research/synthetic_review_comparison.py OUTPUT_DIR --workers 4
```

Set `OUTPUT_DIR` to a new directory or a prior run with the same recorded provenance. Each completed seed has its own receipt. The two complete runs had byte-identical summaries, including all signed shortlist inventories, data hashes and held-row fingerprints. An independent tally from the signed inventory matched all case and scenario counts. This experiment needs no clinical data or private benchmark inputs.

**Table S6. Review shortlist outcomes by synthetic scenario**

| Scenario | Workflow | Supported / 24 | Filled / 24 | Unsupported / filled | Affected / 8 |
| --- | --- | ---: | ---: | ---: | ---: |
| Null | TGX reference Act | 0/24 | 0/24 | n/a | 0/8 |
| Null | EBM ranking | 0/24 | 0/24 | n/a | 0/8 |
| Null | Marginal logistic | 0/24 | 0/24 | n/a | 0/8 |
| Null | Adjusted logistic | 0/24 | 0/24 | n/a | 0/8 |
| Direct | TGX reference Act | 16/24 | 16/24 | 0/16 | 0/8 |
| Direct | EBM ranking | 15/24 | 15/24 | 0/15 | 0/8 |

| Scenario | Workflow | Supported / 24 | Filled / 24 | Unsupported / filled | Affected / 8 |
| --- | --- | ---: | ---: | ---: | ---: |
| Direct | Marginal logistic | 15/24 | 15/24 | 0/15 | 0/8 |
| Direct | Adjusted logistic | 17/24 | 17/24 | 0/17 | 0/8 |
| Proxy | TGX reference Act | 17/24 | 17/24 | 0/17 | 0/8 |
| Proxy | EBM ranking | 17/24 | 22/24 | 5/22 | 5/8 |
| Proxy | Marginal logistic | 16/24 | 22/24 | 6/22 | 6/8 |
| Proxy | Adjusted logistic | 17/24 | 18/24 | 1/18 | 1/8 |
| Recording | TGX reference Act | 14/24 | 22/24 | 8/22 | 8/8 |
| Recording | EBM ranking | 15/24 | 23/24 | 8/23 | 8/8 |
| Recording | Marginal logistic | 15/24 | 23/24 | 8/23 | 8/8 |
| Recording | Adjusted logistic | 16/24 | 24/24 | 8/24 | 8/8 |

In all eight recording tables, the single unsupported item for every method was the post-outcome recording indicator. In the proxy scenario, EBM and the marginal screen selected the designated proxy on four and five tables, respectively. All three baselines selected the same independent nuisance column on seed 82420. The source artifact includes all signed shortlist items and scorer inputs. Its summary SHA-256 is `8213fc505a7a5d471cf3b8ad8b216dfb0fdbfa03e8e3d91f35be840c8d5cec1c`. Synthetic comparison receipt (private research archive: `research/evidence/tgx-synthetic-review-comparison-2026-11-27.json`).
